# Multimodal AI models for reducing overtreatment of grade group 2 prostate cancer

**DOI:** 10.64898/2026.12.28.26371631

**Authors:** James T. Anibal, Andreanna Le, George Ji, Benjamin D. Coffey, Hangcheng Fu, Patrick Michael, Braden Millan, William Azar, Sandeep Gurram, Ashley Gallagher, Peter A. Pinto

**Affiliations:** Center for Interventional Oncology, NIH Clinical Center, National Institutes of Health, Bethesda, Maryland, USA; Computational Health Informatics Lab, Institute of Biomedical Engineering, Oxford, UK; Urologic Oncology Branch, National Cancer Institute, Bethesda, Maryland, USA

## Abstract

Prostate cancer (PCa) is a leading cause of cancer-related death among men worldwide. While interventions exist that improve survival rates, overtreatment of milder disease can cause lasting harm to quality of life, including incontinence and erectile dysfunction. Due to uncertainty about future progression risk, Grade Group 2 (GG2) prostate cancer cases present a particular challenge for treatment planning and care management. As a result, these patients often undergo definitive treatment despite the potential to remain on active surveillance. Artificial intelligence systems trained on complex data may provide a solution. These models could be used to identify subtle, high-dimensional patterns that forecast the future need for intervention, facilitating clinical decision support and reducing overtreatment. This work presents a multimodal AI system in which predictions from a tabular model were integrated with standardized clinical notes and input into a pretrained large language model (LLM) for a final, adjusted output probability. Upon evaluation in a cohort of 263 GG2 prostate cancer patients, the pipeline achieved an AUC of 0.86 on the task of predicting intervention within one year of either study enrollment or first available biopsy data, whichever is later. This method significantly outperformed XGBoost (AUC 0.80), the same pipeline without clinical notes (AUC 0.79), and the LLM without the reference prediction (AUC 0.81). These results demonstrate the complementary predictive value of specialized tabular models trained for specific tasks, foundation models applied in zero-shot contexts, and unstructured clinical notes, indicating the potential of multimodal AI to improve management of GG2 prostate cancer and reduce unnecessary intervention.

## 1. Introduction

Prostate cancer (PCa), a leading cause of cancer-related death among men, has recently shown an increase in incidence after a prior period of decline.^1–2^ Likely contributors include population aging, westernization of diet and lifestyle, and obesity.^3–8^ Clinical evaluation begins with prostate-specific antigen (PSA) testing and digital rectal examination, with suspicious findings prompting MRI-based characterization and tissue biopsy for histopathological grading. Risk stratification integrates the resulting Gleason grade group (GG) with PSA level and clinical stage to classify patients based on likelihood of metastasis. Patients with favorable intermediate risk profiles are candidates for active surveillance (AS), a monitoring strategy using serial PSA measurement, imaging, and repeat biopsy to detect progression while treatment may still be effective.^9^ Potential interventions include radical prostatectomy and radiation therapy with or without androgen-deprivation therapy.^10–11^ Focal therapy offers a less invasive alternative for select patients in intermediate risk categories, ablating the index lesion while preserving the surrounding gland to minimize functional morbidity.^12^

Grade group 2 (GG2) PCa disease spans both favorable and unfavorable intermediate-risk categories, creating uncertainty in treatment planning compared to more lethal cancers with established, highly necessary interventions (Table 1). For patients meeting favorable intermediate-risk criteria, current guidelines permit AS or definitive treatment (NCCN 2026), creating a critical decision point where the optimal path remains uncertain.^13^ The five-year cancer-specific survival rate for localized disease exceeds 99%, yet definitive treatment carries durable morbidity: urinary incontinence, bowel dysfunction, and erectile dysfunction can diminish quality of life.^14–15^ Despite growing evidence that select GG2 patients, particularly those with low-volume pattern 4 disease and favorable clinicopathologic profiles, can be safely managed with AS, many still receive definitive treatment.^16^ Intervening too early imposes years of treatment-related harm, while extending surveillance too long risks progression to advanced disease.^17–19^ This uncertainty is compounded in settings that lack subspecialty expertise.^20^

**Table 1.** Grade Group classification for characterizing Prostate Cancer Aggressiveness.

| Grade Group | Gleason Score | Histology | Typical Risk Classification | Typical Management |
|---|---|---|---|---|
| 1 | ≤6 (3+3) | Well-differentiated | Low | Active surveillance (preferred) |
| 2 | 7 (3+4) | Predominantly pattern 3 with some pattern 4 | Favorable to unfavorable intermediate | Active surveillance or definitive treatment (favorable); definitive treatment (unfavorable) |
| 3 | 7 (4+3) | Predominantly pattern 4 with some pattern 3 | Unfavorable intermediate | Definitive treatment |
| 4 | 8 (4+4, 3+5, 5+3) | High-grade, undifferentiated | High | Definitive treatment |
| 5 | 9-10 (4+5, 5+4, 5+5) | Very high-grade, poorly differentiated | Very High | Definitive treatment |

Artificial intelligence (AI), if implemented in healthcare classification and grading tasks, offers the potential to refine decision-making for patients with localized prostate cancer. Past work has shown that deep learning models yield high concordance with expert pathology in Gleason grading (quadratic Cohen’s kappa 0.918, mean pairwise kappa 0.62 vs. expert range: 0.60–0.73).^21–22^ The introduction of more sophisticated deep learning architectures, including transformers, allowed the field to progress beyond basic grading tasks; a BERT pipeline trained on clinical notes detected PCa risk factors with higher sensitivity than radiologists and GPT-4 has shown promise in extracting structured variables from PCa pathology reports, suggesting that LLM-based data abstraction may help standardize model inputs.^23–24^ Such tools operate upstream of the models presented by this work, as the extracted variables must be known at the time of intervention decisions.

Other studies have demonstrated that PCa progression during AS can be predicted using routine clinical variables alone. The Canary-EDRN Active Surveillance Biopsy Risk Calculator estimates disease upgrading risk using PSA, percent positive biopsy cores, age, and prior biopsy history (AUC 0.72).^25^ Dynamic “risk-stability” models incorporating similar variables have achieved comparable discrimination (AUC>0.70), identifying low-risk subgroups with high negative predictive value.^26–27^ Support vector machines further outperformed traditional logistic regression at this task (best F1 score 0.586 vs. 0.182), indicating that routine clinical variables carry predictive signal that linear models may fail to capture.^28^ These prior studies established that signals of PCa progression are detectable from standard electronic health record (EHR) variables, but most models were trained on GG1 patients already enrolled in AS using data collected after the initial management decision. Therefore, GG2 patients who could safely remain on AS often undergo premature definitive treatment, unnecessarily compromising their quality of life. This work presents a pipeline for predicting future intervention needs in GG2 PCa patients, trained on variables available prior to the final clinical decision. Contributions include:

1. Introduction of a multimodal AI pipeline that uses structured variables, engineered features (i.e., the ratio of positive cores to total cores) derived from existing clinical guidelines, and unstructured notes for the task of predicting if a patient would require intervention in the next year.^24^ Gradient boosted machine learning models were first trained and validated on the structured features using cross-validation techniques. Resulting out-of-fold predictions were then used as inputs to a frontier large language model that generated an adjusted probability of intervention based on summarized clinical notes describing encounters with the care team. The prediction is based on data available up to a set landmark date, either study enrollment or the time point of first available biopsy data, whichever is later.
2. Application of entropy estimation techniques to assess the uncertainty of predictions generated by the gradient boosted model (XGBoost). Analyses could then be performed to evaluate the impact of LLM probability adjustment on complex samples where conventional machine learning failed to provide a confident output. The aim of this work was to develop a multimodal AI system that may reduce the risk of medical error while still maximizing the potential for quality-of-life improvement.

## 2. Datasets

Data used in this study was collected from patients with prostate lesions enrolled in the single-center NCI-16-C-0010 protocol at the National Institutes of Health (NIH) Clinical Center. Structured variables were extracted directly from the Biomedical Translational Research Information System (BTRIS) at the NIH and from clinical documents via the LLM-driven pipeline developed by Azar et al.^24^ GPT-4 performed this task using an optimized prompt with the following components:

1. **System prompt:** Establishes the role as a medical assistant supporting NIH researchers and instructs the LLM to generate structured data from clinical documents.
2. **Task prompt:** Provides variable-specific instructions (e.g., how to extract prostate weight, Gleason sum, EPE/ECE status), including output format (JSON), handling of edge cases, and instructions on which sections of the report to ignore.
3. **Clinician feedback:** Summarized expert feedback (given to the LLM) from prior extraction rounds is appended to guide the model toward generating an accurate output.

Table 2 describes the key tabular variables used for model development, which included 51 features with established clinical value, including multiparametric MRI parameters, biopsy histopathology, comorbidity indices, and demographics.

**Table 2.** Key prostate cancer evaluation features used for AI model predictions.

| **Feature** | **Domain** | **Type** |
|---|---|---|
| PSA (ng/mL) | PSA / Laboratory | Continuous |
| PSA Density | PSA / Laboratory | Continuous |
| Prostate-Specific Antigen (referral) | PSA / Laboratory | Continuous |
| Elevated PSA Flag | PSA / Laboratory | Binary |
| Prostate Volume (cc) | MRI | Continuous |
| Lesion Count | MRI | Discrete |
| EPE/ECE on MRI | MRI | Binary |
| SVI on MRI | MRI | Binary |
| Highest PI-RADS Score | MRI | Ordinal |
| EPE Score | MRI | Ordinal |
| Index Lesion PI-RADS | MRI | Ordinal |
| Index Lesion Size (cm) | MRI | Continuous |
| Index Lesion T2W Score | MRI | Ordinal |
| Index Lesion DW Score | MRI | Ordinal |
| Index Lesion DCE | MRI | Binary |
| Index Lesion NIH Score | MRI | Ordinal |
| Index Lesion EPE Score | MRI | Ordinal |
| Index Lesion Zone | MRI | Categorical |
| Index Lesion Laterality | MRI | Categorical |
| Index Lesion Apex/Mid/Base | MRI | Categorical |
| Index Lesion Location (APML) | MRI | Categorical |
| Index Lesion Location (L/M/U) | MRI | Categorical |
| Bone Metastasis | MRI | Binary |
| Lymph Node Metastasis | MRI | Binary |
| Total Cores Taken | Biopsy | Discrete |
| Total Cores Positive | Biopsy | Discrete |
| Systematic Cores Count | Biopsy | Discrete |
| Targeted Cores Count | Biopsy | Discrete |
| Positive Systematic Cores | Biopsy | Discrete |
| Positive Targeted Cores | Biopsy | Discrete |
| Max Percentage of Cancer in a Core | Biopsy | Continuous |
| ASAP/AG Presence | Biopsy | Binary |
| HGPIN Presence | Biopsy | Binary |
| Transperineal Biopsy Flag | Biopsy | Binary |
| Adverse Pathology Flag | Biopsy | Binary |
| Benign Biopsy Flag | Biopsy | Binary |
| Max Cancer Size (mm) | Biopsy | Continuous |
| Uncomplicated Diabetes Mellitus | Comorbidity (CCI) | Binary |
| Myocardial Infarction | Comorbidity (CCI) | Binary |
| Age-Comorbidity Points | Comorbidity (CCI) | Discrete |
| Liver Disease | Comorbidity (CCI) | Binary |
| Past History of Prostate Cancer | Clinical | Binary |
| Past History of Prostate Biopsy | Clinical | Binary |
| Past History of Prostate MRI | Clinical | Binary |
| International Prostate Symptom Score (IPSS) | Clinical | Discrete |
| Sexual Health Inventory for Men (SHIM) score | Clinical | Discrete |
| Urinary Quality of Life score | Clinical | Discrete |
| PDE5-inhibitor use | Clinical | Binary |
| Pad Use | Clinical | Binary |
| BMI | Clinical | Continuous |
| Age | Demographics | Continuous |

In addition to the features above (Table 2), 30 engineered features were derived from the clinical variables by encoding established clinical logic such as PSA density, biopsy core positivity ratios, and National Comprehensive Cancer Network (NCCN) guideline threshold indicators that urologists use in practice but AI models would need to capture implicitly and could be missed as a result. These include normalized ratios (e.g., positive cores/total cores), binary clinical thresholds (e.g., PSA density ≥ 0.15 ng/mL/cc), interaction terms capturing joint risk (e.g., PI-RADS *×* positive cores), and composite scores (e.g., Charlson Comorbidity Index). Multiple additional demographic categories (3), laboratory test results (7), and vital signs (6) with missingness rates at or below 10% were also included in model training sets. Labs and vital signs were reported as the mean and most recent values from the included time points (3 years prior to enrollment through the set landmark date). Descriptions for these features can be found in the Supplementary Materials (S1-S9).

### 2.1 Clinical Notes

In addition to structured tabular data, which was extracted from the EHR and pathology reports, clinical notes were also used as inputs to predictive AI models. The longitudinal note history was retrieved from the institutional EHR, yielding 20,342 documents across the cohort of patients with such data available (n=1367). Notes were narrative clinical encounter documentation generated predominantly at the enrolling institution (NIH Clinical Center), comprising standard sections such as chief complaint, history of present illness, review of systems, physical examination, medication review, and diagnostic results (e.g., PSA and prostate biopsy findings). This unstructured data was used to capture clinical reasoning, treatment discussions, and management decisions not reliably recorded in structured fields. Treatment delivered at outside facilities appeared only where documented within these notes. Each note carried a day-from-index timestamp, enabling temporal ordering relative to enrollment.

All clinical notes (n=20,342) were de-identified on institutional compute resources according to the HIPAA Safe Harbor method, using a two-stage pipeline: a RoBERTa model fine-tuned for medical note de-identification trained on the i2b2 2014 corpus to tag context-dependent protected health information (PHI), followed by a deterministic regular-expression search and rule-based filter for structured identifiers (Figure 1A).^29–31^ All date expressions were redacted from note text, with relative day-offsets retained only in structured data. Each patient was assigned a unique study identifier in place of the medical record number, and the crosswalk was held only on the local workstation. The de-identified corpus was assessed via five independent methods (Figure 1B). Two reviewers read note samples independently, and any leaks found were fixed with rules applied to the full corpus. The automated scan of all 20,342 clinical notes returned zero patterned identifiers. Two large language models (LLMs) then audited the corpus locally and flagged any potential instances of PHI: MedGemma-4B, which was trained specifically for clinical text, and Llama 3.1 Instruct, a general domain model chosen to catch names, places, and number identifiers. Residual PHI leaks were then redacted by deterministic exact-string replacement.^32–33^ Finally, two reviewers manually evaluated 500 note samples (250 per reviewer) on the de-identified corpus (500 total, one note per patient, randomly sampled, no overlap). No instances of PHI were identified by this process. Data modalities were linked at the patient level through pseudonymous single study identifiers.

**Figure 1.**
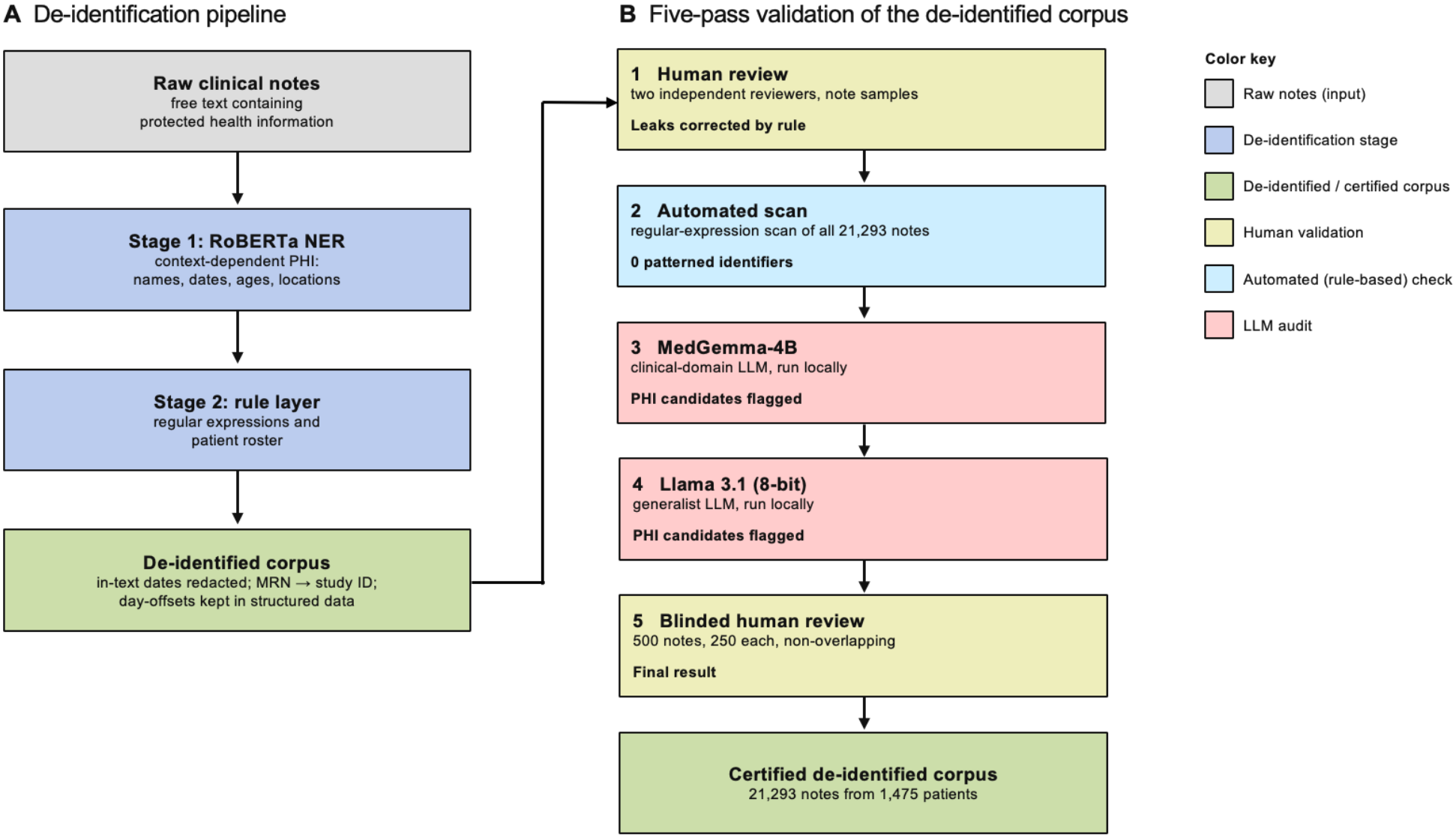
De-identification of the clinical notes. **(A)** Two-stage pipeline: a RoBERTa named-entity-recognition model followed by a rule-based layer, producing the de-identified corpus. **(B)** Five independent validation passes applied to the corpus.

### 2.2 Extraction of Treatment Outcomes

Following de-identification, treatment outcomes were extracted from the notes using an LLM with reasoning capabilities (GPT-5-mini, OpenAI).^34^ For each patient, the model processed the de-identified note history to extract treatment statuses across the four primary treatment modalities considered in this study: radical prostatectomy, radiation therapy, androgen-deprivation therapy, and focal therapy. The model was prompted to return a discrete status (administered, planned, discussed, or not mentioned at all in the note), a verbatim supporting quote, and a day-from-index reference where present to facilitate the development of a time-series for each patient. As shown in Table 3, the model, run with reasoning effort set to medium and default sampling parameters, was also instructed to favor sensitivity and to explicitly flag any uncertain cases. Output consistency was enforced by strict JSON-schema structured-output decoding.^35^

**Table 3.** Treatment categories used in outcome extraction, applied to each modality.

| **Status** | **Definition** | **Example Note Language** |
|---|---|---|
| Administered | Treatment recorded as delivered or completed | “s/p radical prostatectomy”; “completed external beam radiation” |
| Planned | Documented as intended; delivery not confirmed in the note | “Scheduled for prostatectomy”; “will proceed with radiation” |
| Discussed | Raised as a potential option but not confirmed at that encounter | “Discussed surgery vs. radiation; patient considering options” |
| Not Mentioned | Modality not referenced in the note | N/A |
| Uncertain | Set on any status when evidence is weak, indirect, or contradictory; assignment favors sensitivity. | “…getting salvage radiation … first treatment is today” (patient-reported, outside facility). |

Each possible treatment (radical prostatectomy, radiation therapy, androgen-deprivation therapy, and focal therapy) was evaluated separately. For each status, the model returned verbatim evidence and a time reference (days from index) where present. Extraction quality was assessed in two ways. First, as a check of faithfulness to the source, each treatment or date returned by the model carried a supporting quote matched against the note text; 98.2% of approximately 6,100 quotes matched verbatim, the remainder reflecting formatting (locator tags, whitespace) rather than unsupported content, and no extracted treatment lacked a corresponding passage. Second, two reviewers examined 20 patient charts (10 each, non-overlapping). Both the treatment status and modality derived by the model matched the manual determination in all of the reviewed cases.

### 2.3 Outcome Definition and Labeling of Samples

Each patient was assigned a label that represented the disease management decision made within one year of the set landmark date, defined as either study enrollment or first available biopsy data (including the subsequent results, reports, and consultation notes), whichever was later. Outcomes included active surveillance (no treatment documented within the window), planned (treatment documented but delivery not confirmed within the window), and intervention (treatment confirmed delivered within the window). For the purposes of AI model development, a documented treatment plan constituted a clinical decision; accordingly, planned treatments were grouped with confirmed interventions. The clinical decision support tools introduced by this study were designed to support intervention planning through identification of subtle risk predictors in underlying pathology. As such, the inclusion of clinician intent would be a source of leakage, potentially causing premature convergence during training, optimistic results, and poor generalization to uncertain cases. Because management decisions were made within a specialized prospective trial at the NIH Clinical Center, intervention within one year was treated as a proxy for clinical necessity.

### 2.4 Exclusion Criteria for Training and Evaluation Sets

Patients without a structured feature extraction result or who underwent intervention after consent but before the initial workup were excluded from the dataset. The full training dataset consisted of 1,335 patients in the training cohort, encompassing samples from all grade groups (GG0-GG5). The GG2 evaluation set was further filtered to exclude data samples for which the label was uncertain, there was no record of intervention but insufficient follow up data to confirm continued active surveillance after 1 year, or the patient had a prior history of definitive treatment before enrollment in the trial (Table 4). This resulted in 263 samples that were used in the calculation of performance metrics through cross-validation with splitting at the patient level.

**Table 4:** Study Exclusion Criteria.

| **Criteria** | **Justification** | **Application** |
|---|---|---|
| No structured data | Insufficient data with which to train the tabular model used to generate predictions for LLM adjustment | Exclusion criterion was applied to both training and evaluation sets |
| Intervention recorded after consent but before the collection of initial biopsy/MRI data | In cases where intervention (e.g., radical prostatectomy) was performed successfully prior to workup, baseline data would represent a different physiological state than an input sample for a clinical decision support model applied before finalizing treatment decisions. | Exclusion criterion was applied to training and evaluation sets |
| Intervention within 30 days of the landmark date. | In cases where the intervention was performed within 30 days of the landmark, the decision to treat was likely made immediately and clinical decision support tools would be inapplicable. | Exclusion criterion was applied to the evaluation set to maximize the likelihood that results were from samples with minimal label noise. Samples were kept in the training set as a source of positive signal (physiology would generally match the intervention cohort), but excluded from the evaluation set due to misalignment with the proposed application of the AI model (decision was clear and already made). |
| Insufficient follow up to confirm active surveillance after 1 year. | Patients in this category were on active surveillance, but had insufficient time points to determine if an intervention was ultimately required within 1 year. | Exclusion criterion was applied to the evaluation set to maximize the likelihood that results were from samples with minimal label noise. Samples were kept in the training set as a weaker source of negative signal (active surveillance was the last known status of the patients in this group). |
| Plan documented in the notes, but no indication that the plan was implemented and insufficient follow up to confirm active surveillance after 1 year. | Patients in this category had a treatment described in the notes, but the data was missing any downstream confirmation that the intervention was performed or canceled by the care team. | Exclusion criterion was applied to the evaluation set due to the lack of confirmation. This was done due to potential label noise caused by the lack of confirmation. Samples were kept in the training set as a weaker source of positive signal (decision to treat was present). |
| Some history of treatment prior to study enrollment | Underwent some treatment prior to enrollment in the study, but still in active surveillance and monitoring need for second intervention (over 15% of these patients ultimately required additional treatment). | Exclusion criterion was applied to the evaluation set because the intended downstream use case of the model is clinical decision support within patient populations where no treatment decisions have been made at the time of inference. Samples were kept in the training set as a weaker source of signal associated with outcomes of cancer monitoring. |
| Uncertain Label | The LLM extraction pipeline was able to assign a label through inference or analysis of conflicting information in the notes. | Exclusion criterion was applied to the evaluation set to maximize the likelihood that results were from samples with minimal label noise. Samples were kept in the training set as an additional, weaker source of signal (the LLM processing pipeline was able to assign an outcome with limited confidence). |

The filtered samples were kept in the training cohort as a source of additional signal. This approach was similar to weak supervision techniques that have been found to improve clinical prediction results when compared to models trained on smaller datasets with validated labels.^36–38^ Distributions of key demographic and clinical variables can be found in Table 5.

**Table 5.** Patient Demographics and Clinical Characteristics of the NCI Prostate Cancer Dataset. Percentages for each variable were computed from the patient pool with a recorded value (excluding missing data).

| **Characteristic** | **Training Cohort (N = 1,335)** | **Evaluation Cohort of Patients with Grade Group 2 Disease (N = 263)** |
|---|---|---|
| **Outcome** |  |  |
| Active Surveillance | 801 (60.0%) | 121 (46.0%) |
| Intervention | 534 (40.0%) | 142 (54.0%) |
| **Grade Group** |  |  |
| Unknown | 49 (3.7%) | – |
| 0 | 74 (5.5%) | – |
| 1 | 422 (31.6%) | – |
| 2 | 421 (31.5%) | 263 (100.0%) |
| 3 | 148 (11.1%) | – |
| 4 | 120 (9.0%) | – |
| 5 | 101 (7.6%) | – |
| **Race** |  |  |
| White | 992 (74.3%) | 205 (77.9%) |
| Black or African American | 226 (16.9%) | 38 (14.4%) |
| Asian | 50 (3.7%) | 8 (3.0%) |
| Unknown | 41 (3.1%) | 7 (2.7%) |
| Other | 26 (1.9%) | 5 (1.9%) |
| **Clinical** |  |  |
| PSA, ng/mL | 6.2 (4.5–9.1) | 5.7 (4.4–8.1) |
| PSA Density, ng/mL/cc | 0.1 (0.1–0.2) | 0.1 (0.1–0.2) |
| Prostate Volume, cc | 46.0 (35.0–62.0) | 46.0 (33.5–62.5) |
| BMI | 27.7 (25.1–30.5) | 27.7 (25.4–29.7) |
| Index Lesion Size, cm | 1.4 (1.0–1.9) | 1.4 (1.0–1.9) |
| Max Cancer Size, mm | 5.0 (3.0–8.5) | 6.0 (4.0–8.0) |
| CCI Age Points | 2.0 (1.0–3.0) | 2.0 (1.0–2.0) |
| Highest PI-RADS ≥ 4 | 891 (77.7%) | 215 (86.3%) |
| Positive Cores > 2 | 772 (61.0%) | 186 (70.7%) |
| Lesion Count > 1 | 680 (54.6%) | 144 (57.4%) |
| Total Cores Taken | 14.0 (10.0–16.0) | 14.0 (12.0–16.0) |
| Positive Cores | 3.0 (2.0–6.0) | 4.0 (2.0–6.0) |
| Core Positivity Ratio | 0.3 (0.1–0.5) | 0.3 (0.2–0.5) |

## 3. Methods

In this section, methodologies for data preprocessing and supervised modelling (Fig. 2) are described in detail.

**Figure 2:**
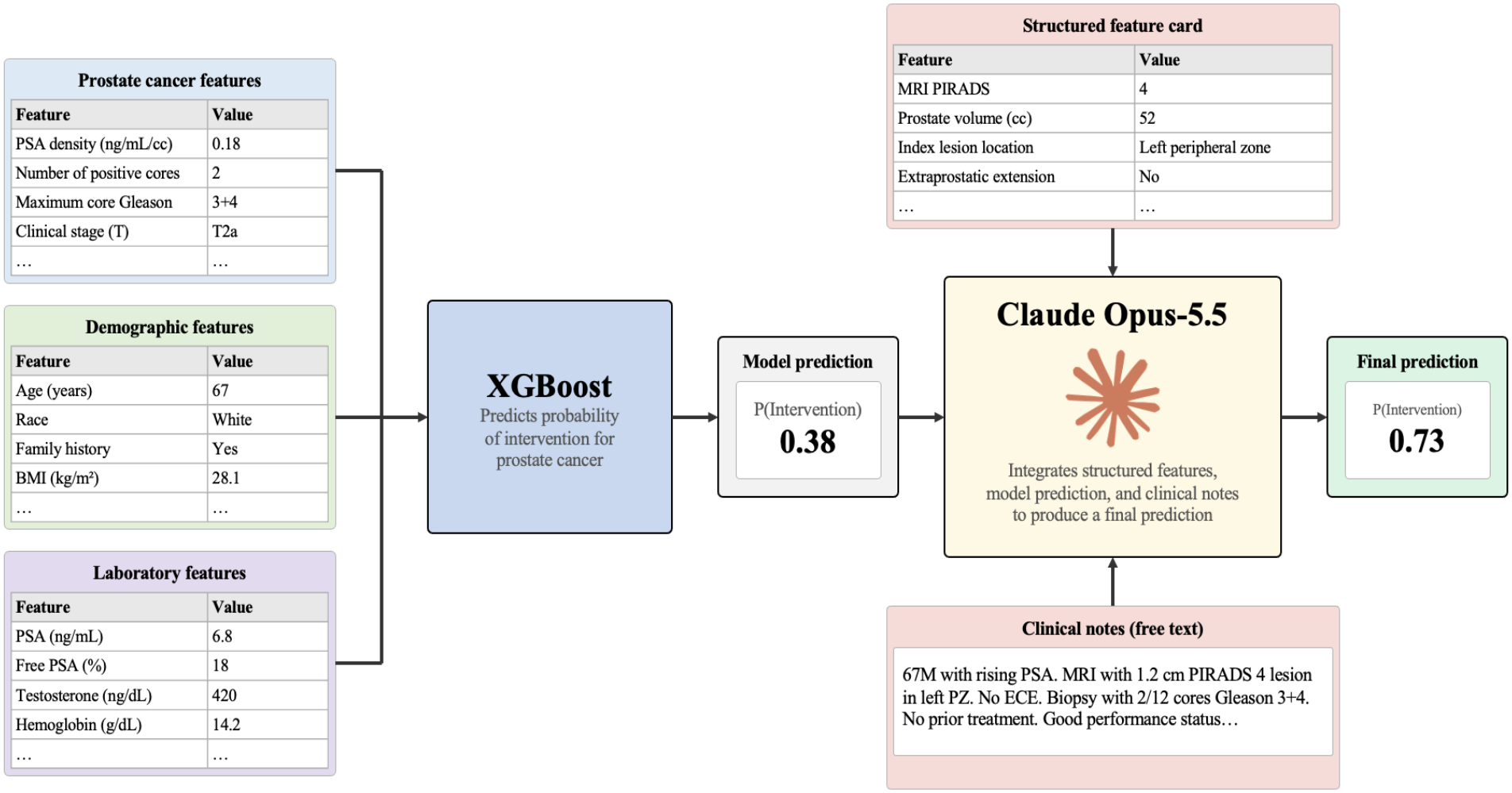
Pipeline used for predicting future intervention need in GG2 prostate cancer cases, including (1) classification of tabular data using XGBoost and (2) adjustment of the structured baseline prediction using an LLM that was instructed to analyze de-identified note summaries.

**Figure 3:**
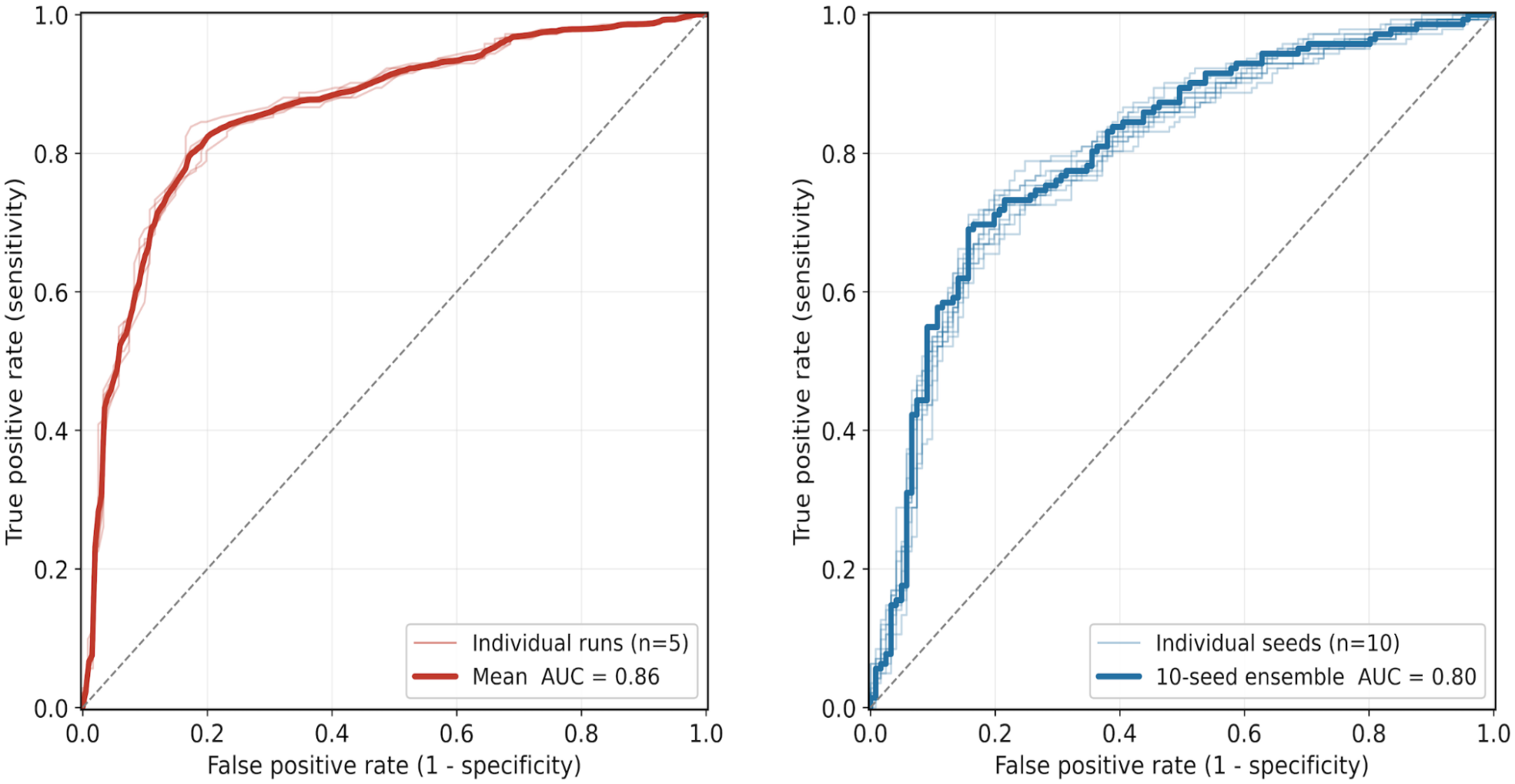
ROC-AUC curves for XGBoost and the integrated LLM pipeline when applied to the study cohort of 263 patients with GG2 prostate cancer

### 3.1 Tabular Data Preprocessing

The first step in the preprocessing pipeline was the removal of leakage variables or other sources of false signal from the dataset. Clinical features directly linked to the target were removed from the dataset prior to training models (e.g., the time between MRI and biopsy, as extended gaps may indicate stable disease). Categorical variables were one-hot encoded based on the training dataset. Imputation was then performed on the continuous variables to address indirect leakage in the dataset. Missingness may be higher in cases where the decision to intervene was made rapidly and, as a result, additional surveillance tests were not performed nor reflected in the dataset. The model developed for the purpose of this study would be applied to support the decision after a reasonable data profile was available for the patient. Thus, samples from patients undergoing immediate intervention would have never been input into the system. To help resolve this indirect leakage, the multivariate imputation by chained equations (MICE) algorithm was fit to the training data (and applied to validation sets), with the maximum number of iterations set to 10 and a Bayesian Ridge regression for value estimation.^39^ The Gleason Grade group was also removed from the dataset. Intragroup separation for GG2 disease was the primary focus of this study (i.e., among GG2 patients, the AI model will be used to support the decision to continue active surveillance or proceed with an intervention).

### 3.2 Preprocessing of Clinical Notes

To ensure the clinical notes would not leak outcomes during model training or validation, the notes were again analyzed by GPT-5-mini (OpenAI).^34^ The LLM was first instructed to redact the notes based on the prompt shown in Table 6. This was done to remove any indicators of patient or clinician preference, mentions of planned treatment listed in the text, recommendations from the care team, references to possible surgical interventions, and other factors that could influence model predictions but were unrelated to prostate cancer biology or patient health history. The notes were then converted into a standardized format so that evidence of redaction could not function as a proxy for outcomes (see Table 6 below).

**Table 6:** Prompts used for leakage removal and standardization of clinical notes.

|  |  |
|---|---|
| Redaction | Produce a redacted version of the NOTE that removes ALL content related to disease management decisions. Preserve every objective clinical/physiological finding VERBATIM.<br>REMOVE (delete these spans entirely): any recommendation, decision, plan, or patient preference about the option to remain on active surveillance or pursue active treatment (surgery/prostatectomy, radiation, ADT/hormonal, focal therapy). Examples to delete: "recommend prostatectomy", "will proceed with surgery", "patient elected surveillance", "prefers definitive treatment", "plan: active surveillance", "scheduled for RARP".<br>DROP THE WHOLE NOTE (output exactly: DROP) if the note describes actions taken for DIRECT PRE-OPERATIVE / PRE-TREATMENT PREPARATION. Examples include pre-operative labs or testing, anesthesia evaluation/consult, surgical/cardiac/medical clearance, pre-admission testing, staging imaging obtained for treatment planning (PSMA-PET, PET/CT), surgical consent, bowel prep, or stopping anticoagulation before surgery.<br>IMPORTANT: a prostate BIOPSY is DIAGNOSTIC, not treatment. Biopsy scheduling, biopsy consent, or stopping anticoagulation before a BIOPSY is NOT pre-operative preparation. Do NOT drop notes that indicate biopsy prep.<br>KEEP VERBATIM: PSA values, MRI findings (PIRADS, lesion size/location, EPE, SVI), biopsy pathology (Gleason/grade group, cores, % involvement, PNI, cribriform/IDC), other imaging findings, labs, vital signs, exam/DRE, symptoms, comorbidities, medications, family history, age.<br>Do NOT summarize, rephrase, or add any additional content. Output the redacted note text, or exactly DROP. |
| Standardization | You write an objective clinical summary of a single note. Output the summary only. Below is ONE clinical note.<br>SUMMARIZE: generate an objective summary capturing every physiological and diagnostic finding in the note.<br>Examples: PSA values (with timing if given), DRE/prostate exam, prostate volume, MRI findings (PIRADS, lesion size/location, EPE, SVI), biopsy pathology (Gleason/grade group, cores positive/total, % involvement, PNI, cribriform/IDC), other imaging findings, labs, vital signs, urinary/sexual symptom scores, comorbidities, family history, medications, age.<br>EXCLUDE: any management recommendation, treatment decision, plan, patient preference, or disposition.<br>STYLE: Do NOT use interpretive adjectives (no "high-risk", "significant", "concerning", "extensive", "aggressive", "favorable", "unfavorable").<br>If the note contains no objective clinical/diagnostic findings, output an empty string. Output the summary only. |

### 3.3 XGBoost

For structured data analysis, XGBoost was chosen due to benchmarking results that established this technique as state-of-the-art on tabular datasets in many different domains.^40–41^ To optimize the stability and reproducibility of results, the classifier was evaluated by repeated nested cross-validation. The GG2 evaluation cohort (n=263) was split into 20 stratified outer folds. For each fold, the model was trained on all remaining patients in the training cohort (across all grade groups). Hyperparameters were optimized through a random search over 50 candidate sets that were tested through 5-fold inner cross-validation, and the preprocessing steps (imputation and one-hot encoding) were also fitted using only the training partition. The procedure was repeated across 10 random seeds, and out-of-fold predicted probabilities were averaged across seeds to yield a pooled out-of-fold prediction per patient. XGBoost involves a sequential ensemble of weak decision trees, with each new model fit to the gradient of the loss function from predictions made during the preceding step.^40^

#### 3.3.1 Entropy Analysis for Uncertainty Estimation

Following the training and validation of XGBoost, prediction uncertainty was quantified using the Shannon entropy of each predicted intervention probability distribution (*p*), which ranges from 0 bits for a confident prediction (*p* approaching 0 or 1) to 1 bit for a maximally uncertain prediction (*p* = 0.5).^42^ For the purposes of downstream analyses (See Section 4), predictions with entropy values exceeding 0.9 were considered to be in the uncertain subgroup.

### 3.4 LLMs for Clinical Note Assessment and Baseline Prediction Adjustment

Large language models were used to integrate the predictions of XGBoost with the unstructured clinical notes, which may provide more nuanced clinical information. Given the complexity of the task, Claude Opus 5.5 (with reasoning set to low) was selected based on health benchmark performance.^43^ The model was given four primary inputs: (1) the standardized clinical notes (see section 3.2) from within the designated time period, (2) the structured features described in Section 2 and the Supplementary Materials (excluding missing variables, to prevent indirect outcome leakage), (3) XGBoost prediction and cross-validated AUC, and (4) the XGBoost decision threshold set to 0.85 sensitivity on the inner fold validation sets. Opus-5.5 was instructed to evaluate the notes in the context of the structured features and baseline model output, changing the predicted probability to match the contribution of the notes in addressing possible gaps (Table 7).

**Table 7:**
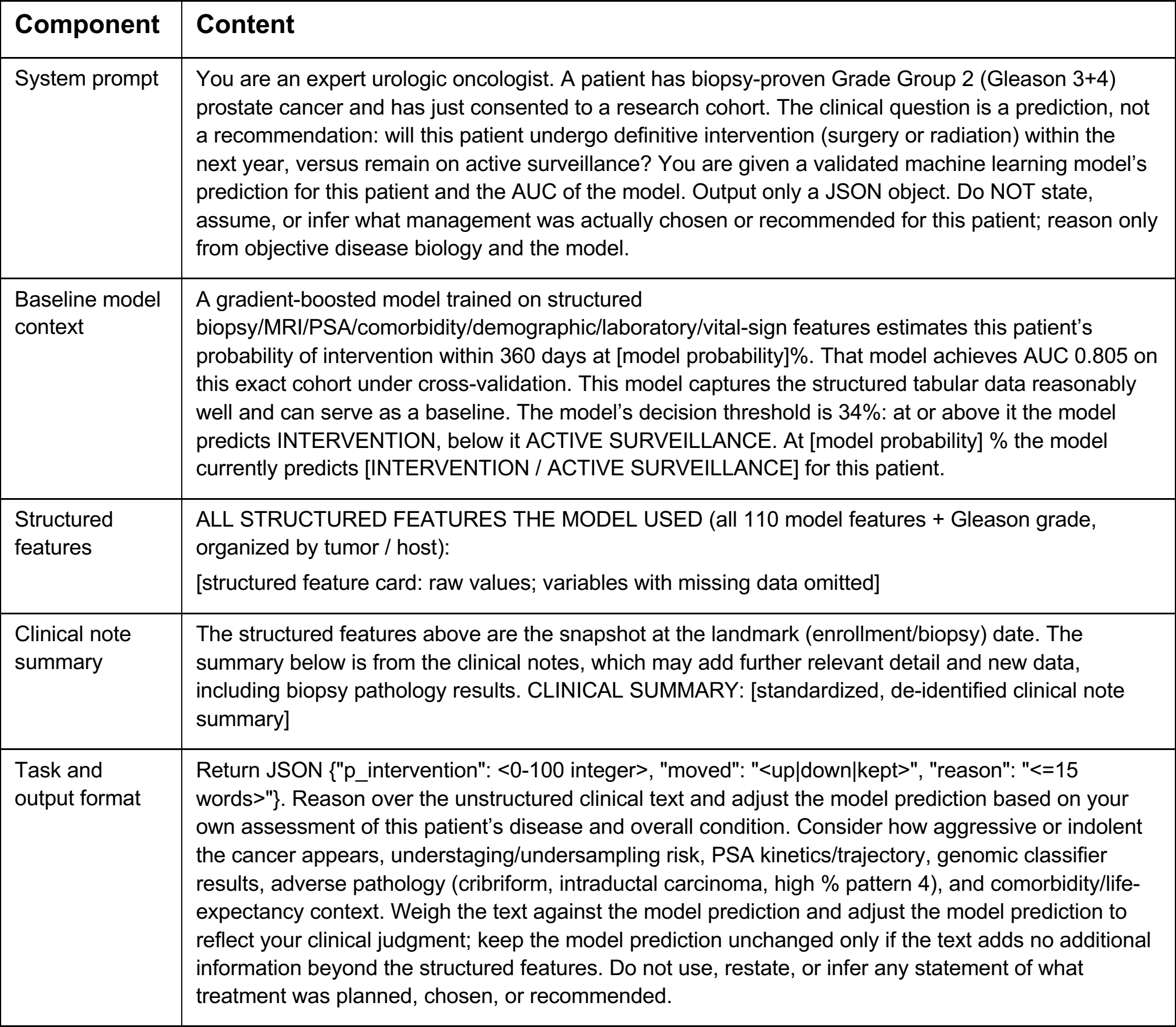
Prompt used by the large language model to adjust the baseline XGBoost prediction.

This method was designed to ensure complementary contributions from both the advanced reasoning capabilities of LLMs and the robustness of models like XGBoost on small, structured datasets. The latter provides an approximately calibrated baseline probability value, obtained through task-specific training on the primary PCa dataset. Predictions from the structured data serve as an initial reference point for the LLM, potentially mitigating multiple known weaknesses of such models, including the generation of probabilistic predictions from numeric features and confidence estimations.^44–47^ This may enable more reliable zero-shot performance from foundation models in cases where PCa data scarcity limits the potential for retraining or fine-tuning of these systems.^48^

## 4. Results

Across 263 Grade Group 2 patients, the XGBoost model obtained an ROC-AUC score of 0.80 at the task of predicting intervention within 1 year (Table 8). In comparison, the integrated pipeline (Fig. 2) with XGBoost reference predictions achieved an ROC-AUC score of 0.86, with a specificity of 0.72 at a fixed target sensitivity of 0.85 using a threshold derived from all other predictions generated during the experiment (a leave-one-out-procedure).^49^ Of the incorrect predictions generated by XGBoost, approximately 35% were corrected by the integrated system. Over 90% of the correct predictions were preserved after adjustment by the LLM. On the patients with uncertain XGBoost predictions (entropy > 0.9 bits), the addition of the unstructured notes and the LLM improved the ROC-AUC score by 10 percentage points. As additional experimental comparisons, the following ablation studies (see Table 8) were performed:

1. Opus 5.5 predicted intervention status from structured features and clinical notes, without the baseline prediction (AUC 0.81, not significantly different from XGBoost).
2. Opus 5.5 predicted intervention status from structured features, without the baseline XGBoost prediction or the notes (AUC 0.73, weaker than the tabular model).
3. Opus 5.5 predicted intervention status from the structured features and the baseline XGBoost prediction (AUC 0.79, not significantly different from XGBoost).

**Table 8:** Comparison of XGBoost and LLM results across different input combinations.

| **Method** | **AUC** | **95% CI** | **DeLong’s Test compared to XGBoost** | **DeLong’s Test compared to Integrated Pipeline** |
|---|---|---|---|---|
| XGBoost only (structured features) | 0.80 | 0.75-0.86 | - | 0.0004 (<0.05) |
| LLM with structured features only (no reference prediction) | 0.73 | 0.67-0.79 | 0.006 (<0.05, significantly lower) | 4.1*x*10-8 (<0.05) |
| LLM with structured features and reference prediction (no notes) | 0.79 | 0.74-0.85 | 0.34 (n.s., >0.05) | 2.2*x*10-5 (<0.05) |
| LLM with structured features and notes (no reference prediction) | 0.81 | 0.77-0.87 | 0.67 (n.s., >0.05) | 0.006 (<0.05) |
| **Integrated Pipeline** (structured features, notes, reference prediction) | **0.86** | **0.82-0.91** | **0.0004 (<0.05)** | - |

LLM results are reported as the mean of five experimental iterations, accounting for minor variations in the outputs of models with reasoning capabilities, which do not support determinism parameters like temperature.

The use of the integrated pipeline to leverage unstructured text alongside structured features and XGBoost model outputs resulted in a statistically significant AUC increase over XGBoost (p-value of DeLong’s test = 0.0004), Opus 5.5 alone (p-value = 0.006), and all other ablation studies listed in Table 8 (p-values < 0.05).^50^ The specificity of the integrated approach (at 0.85 sensitivity) was 15-35 percentage points higher than the other methods. These results indicate the potential importance of multimodality in PCa prognostics.

### 4.1 Probability Calibration

As described in Section 3.4 and shown by the ablation study results in Table 8, language models have demonstrated poor performance on tasks requiring calibrated probabilistic predictions from structured numeric data. To test this limitation in the context of PCa prognostics, the means of the Brier score, calibration slope, and calibration intercept values were calculated for the baseline XGBoost and the integrated LLM pipeline, the top performing system in this study (AUC 0.86). The Brier score, which is the squared difference between the predicted probability and the binary label, represents the margin between the predicted and actual probabilities, regardless of any set threshold used for discrete categorization.^51^ The calibration intercept indicates the global bias of the predictions (generally high or low, irrespective of correctness per patient). The slope shows the extent to which the model predictions tend towards extreme probabilities. Values greater than 1 indicate compression towards the center of the distribution: the predictions lack confidence about the target variable. This may create confusion for end users in clinical settings if all outputs are within a narrow range. Values less than 1 indicate that the model tends to be overly extreme, even in uncertain cases, increasing risk of incorrect action based on confident AI results. Table 9 shows that the integrated LLM pipeline, which includes the tabular model predictions as a reference point, has a lower Brier score and a less biased calibration intercept than XGBoost. Conversely, XGBoost had a more favorable calibration slope.

**Table 9:** Comparison of prediction calibration between XGBoost and the integrated pipeline.

| **Model** | **Calibration Slope** | **Calibration Intercept** | **Brier Score** |
|---|---|---|---|
| XGBoost | **1.18** | +0.41 | 0.19 |
| Integrated Pipeline | 1.40 | **+0.27** | **0.16** |

## 5. Discussion

Experimental results demonstrate that a multimodal AI pipeline, operating on structured features and standardized clinical notes, classifies GG2 prostate cancer patients based on the likelihood of intervention within 1 year (AUC 0.86). This method outperformed comparative ablation studies involving LLM analysis of unimodal structured features with and without the XGBoost reference prediction (AUCs of 0.79, 0.73) and multimodal data without the XGBoost reference prediction (AUC 0.81). The significant AUC increases showed that the integration of specialized tabular classifiers with unstructured note data may help overcome known weaknesses of foundation models (Section 3.4). In contrast, prior models for predicting progression during AS, primarily in GG1 patients, have relied on clinical variables alone, with prospective performance reaching an AUC of 0.74, or imaging approaches combining MRI embeddings with clinical features (AUC 0.86).^52–53^ More recently, multimodal architectures have achieved strong performance in diagnosing prostate cancer, though none have targeted the downstream treatment decision for GG2 patients.^54–57^ For GG2 patients managed with AS, future iterations of the proposed methods may reduce unnecessary treatment and the associated morbidity while still identifying cases likely to undergo intervention in the coming year. The model was trained on variables routinely captured in the EHR, potentially enabling the development of clinical decision support tools for community settings where subspecialty tumor board review is not readily available.^58–59^

### 5.1 Limitations

Despite promising results, there are several limitations that require consideration. The model training dataset consisted of 1,335 patients drawn exclusively from a clinical trial population at the National Cancer Institute. This sample size may constrain model capacity to learn subtle but important patterns, particularly in underrepresented subgroups (in the context of AS decision support) such as GG2, where fewer patients are enrolled in active surveillance. The labels were extracted from unstructured data by an LLM, which could have introduced label noise if clinical context was missed by the model or human reviewers evaluating pipeline efficacy (see Sections 2.2-2.3). These target outcomes were also based on observed treatment decisions at a specialty hospital (the NIH Clinical Center) as an approximate representation of clinical indication. This may have resulted in the mislabeling of positive (intervention) cases where a surgical procedure was not yet necessary. Future supervised models should be trained on data annotated retrospectively by a panel of experts who could determine if observed outcomes match clinical best practices.

In addition, the origin of the data introduces potential biases related to demographics, distinct institutional practices in MRI interpretation, biopsy technique, pathologic grading, and active surveillance entry criteria. These may limit the generalizability of the models when deployed to broader populations. From a translational standpoint, the current level of predictive performance remains below common thresholds required for regulatory approval. Depending on the intended applications, FDA frameworks for clinical decision support software may require demonstration of higher sensitivity and specificity, with validation in prospective multi-site trials involving diverse patient populations.^60–61^ Finally, the structured data extraction pipeline was automated through the prompting of a large language model. Despite demonstrating 99.8% accuracy in the published NEJM AI study, this introduces a non-zero error rate that may worsen with distribution shifts and propagate into the feature space used for prediction.^24^

### 5.2 Future Work

Future work should focus on expanding the dataset in breadth, depth, and institutional diversity. Integration with EHR systems at multiple centers and leveraging scalable text extraction pipelines could substantially increase the available training data while still facilitating the workflow introduced in this study.^23^ With expanded datasets, deep learning architectures such as FT-Transformer could be explored and adapted with customized learning objectives to further improve discriminative performance on multimodal inputs.^62^ Oncological pre-training through public resources, such as the NCI Surveillance, Epidemiology, and End Results (SEER) database, could also improve generalizability.^63^ Ultimately, a validated model deployed through an accessible user interface could serve as a practical tool for patients and clinicians managing prostate cancer. This is particularly relevant in resource-constrained environments and low- and middle-income countries (LMICs), where access to specialized urologic oncology expertise is limited but the prevalence of prostate cancer is increasing on a yearly basis.^64–65^ AI risk stratification tools could meaningfully improve the quality of prostate cancer care.

## 6. Conclusion

This study demonstrates the feasibility of using AI models to predict the need for intervention in GG2 prostate cancer patients using routine clinical, imaging, and histopathologic data. The pipeline, which combines a baseline classifier with a large language model for unstructured data analysis, performs clinical forecasting that balances predictive confidence with necessary deference to expert judgment. These results establish a foundation for future multi-center validation. Scalable tools integrated into the EHR could meaningfully support prostate cancer management across diverse clinical settings.

## Data Availability

The patient datasets analyzed in this study are not publicly available due to patient privacy and confidentiality considerations.

## Acknowledgements

This research was supported [in part] by the Intramural Research Program of the National Institutes of Health (NIH). The contributions of the NIH author(s) were made as part of their official duties as NIH federal employees, are in compliance with agency policy requirements, and are considered Works of the United States Government. However, the findings and conclusions presented in this paper are those of the author(s) and do not necessarily reflect the views of the NIH or the U.S. Department of Health and Human Services.

## Ethics Declaration

The study was conducted in accordance with the Declaration of Helsinki and was performed under protocol NCI-16-C-0010, approved by the institutional review board (IRB) of the National Cancer Institute.

## Informed Consent Statement

Informed consent was obtained from all subjects involved in the study.

