## Supplementary Tables for "Multimodal AI models for reducing overtreatment of grade group 2 prostate cancer"

### Biopsy Core Ratios (S1)

| Feature | Description | Clinical Rationale | Related Citation(s) |
| --- | --- | --- | --- |
| core_pos_ratio | positive_cores / total_cores | Fraction of biopsy cores containing cancer. Higher ratios indicate greater tumor burden and predict reclassification on AS. | Cooperberg et al., JAMA Oncol 2020 (PMID: 32852532); Lonergan et al., J Urol 2020 (PMID: 32519915) |
| sx_pos_ratio | sx_positive_cores / sx_total_cores | Positive core ratio from systematic (non-targeted) sampling. Captures spatially distributed disease missed by targeted biopsy. | Ahdoot et al., NEJM 2020 (PMID: 32130814); Yerram et al., J Urol 2021 (PMID: 33356479) |
| tx_pos_ratio | tx_positive_cores / tx_total_cores | Positive core ratio from MRI-targeted sampling. Targeted biopsies detect higher-grade disease in MRI-visible lesions. | Ahdoot et al., NEJM 2020 (PMID: 32130814); Yerram et al., J Urol 2021 (PMID: 33356479) |
| tx_sx_ratio | tx_cores / sx_cores | Ratio of targeted to systematic cores taken. Reflects biopsy strategy and sampling completeness. | Ahdoot et al., NEJM 2020 (PMID: 32130814) |
| tx_frac | tx_cores / total_cores | Fraction of total cores that were MRI-targeted. Higher values indicate greater reliance on targeted sampling. | Ahdoot et al., NEJM 2020 (PMID: 32130814) |
| sampling_method_diff | sx_pos_ratio - tx_pos_ratio | Difference in positivity between systematic and targeted sampling. Positive values indicate systematic sampling captured more disease. | Ahdoot et al., NEJM 2020 (PMID: 32130814) |

### PSA-Derived Features (S2)

| Feature | Description | Clinical Rationale | Related Citation(s) |
| --- | --- | --- | --- |
| psad_ge_015 | 1 if PSA density >= 0.15, else 0 | PSAD >= 0.15 ng/mL/cc is a widely used threshold for clinically significant disease in AS protocols. | Jones et al., Transl Androl Urol 2018 (PMID: 29732280); Lonergan et al., J Urol 2020 (PMID: 32519915); Pellegrino et al., Eur Urol Focus 2023 (PMID: 36270887) |
| psa_ge_10 | 1 if PSA >= 10, else 0 | D'Amico intermediate-risk threshold. PSA 10-20 ng/mL defines intermediate risk in NCCN guidelines. | D'Amico et al., JAMA 1998 (PMID: 9749478); NCCN Guidelines v3.2024 (PMID: 38626801) |
| psa_ge_20 | 1 if PSA >= 20, else 0 | D'Amico high-risk threshold. PSA ≥ 20 ng/mL defines high risk. | D'Amico et al., JAMA 1998 (PMID: 9749478); NCCN Guidelines v3.2024 (PMID: 38626801) |
| log_psa | ln(1 + PSA) | Log-transformed PSA to reduce skewness. PSA distributions are heavily right-skewed. | Standard statistical practice for skewed biomarkers. |

### PI-RADS Features (S3)

| Feature | Description | Clinical Rationale | Related Citation(s) |
| --- | --- | --- | --- |
| pirads_ge_4 | 1 if highest PI-RADS >= 4, else 0 | PI-RADS 4-5 indicates high probability of clinically significant cancer (predictor of grade upgrading). | Wang et al., J Urol 2020 (PMID: 32716685); Dekalo et al., Can J Urol 2024 (PMID: 39217520) |
| pirads_concordance | 1 if the highest PI-RADS score across all lesions equals the index lesion PI-RADS score, else 0 | Indicator of agreement between the highest and index-lesion PI-RADS scores. Value is most often 1. | Wang et al., J Urol 2020 (PMID: 32716685); Dekalo et al., Can J Urol 2024 (PMID: 39217520) |

### MRI Lesion Features (S4)

| Feature | Description | Clinical Rationale | Related Citation(s) |
| --- | --- | --- | --- |
| lesion_burden | index_lesion_size * lesion_count | Composite MRI tumor burden. Larger lesion size and multiple lesions are associated with clinically significant cancer. | Salami et al., J Magn Reson Imaging 2017 (PMID: 27405584); Morgan et al., AJR Am J Roentgenol. 2017 (PMID: 28609110) |
| index_lesion_vol_ratio | index_lesion_size / (prostate_volume + 1) | Lesion-to-prostate normalization. Higher ratios indicate proportionally larger tumors relative to gland size. | Derived; individual components supported by Salami et al., J Magn Reson Imaging 2017 (PMID: 27405584) |
| psa_per_lesion | PSA / (lesion_count + 1) | PSA normalized by lesion count. Disentangles PSA elevation due to multiple lesions vs. single aggressive lesion. | Derived; individual components supported by Roobol et al., Eur Urol 2012 (PMID: 22104592); Stamatakis et al., Cancer 2013 (PMID: 23821585). |
| epe_svi_flag | max(EPE, SVI) | Extraprostatic extension or seminal vesicle invasion on MRI. Indicates locally advanced disease, disqualifying for AS. | Mehralivand et al., Radiology 2019 (PMID: 30667329); Park et al., Korean J Urol 2010 (PMID: 20495692) |

### Biopsy Pathology Features (S5)

| Feature | Description | Clinical Rationale | Related Citation(s) |
| --- | --- | --- | --- |
| pos_cores_le_2 | 1 if positive_cores <= 2, else 0 | Standard AS inclusion criterion (e.g., PRIAS). <= 2 positive cores indicates low tumor volume. | Jones et al., Transl Androl Urol 2018 (PMID: 29732280); Iremashvili et al., BJU Int 2013 (PMID: 22564446) |
| core_pos_ge_50pct | 1 if core_pos_ratio >= 0.50, else 0 | >= 50% core positivity exceeds most AS inclusion criteria and predicts reclassification. | Jones et al., Transl Androl Urol 2018 (PMID: 29732280); Aghazadeh et al., J Urol. 2018 (PMID: 29288120) |

| | | | |
|---|---|---|---|
| cancer_le_5mm | 1 if max_cancer_size <= 5 mm, else 0 | Tumor length <= 5 mm per core. Longer tumor length independently predicts upgraded disease. | Porcaro et al., Urol Int 2017 (PMID: 27798942) |
| positive_core_density | positive_cores / (prostate_volume + 1) | Volume-adjusted positive core count. Accounts for the effect of gland size on biopsy sampling density. | Sooriakumaran et al., Int Urol. Nephrol. 2012 (PMID: 21706297) |
| grade_concordance | 1 if the systematic-biopsy maximum Gleason grade group equals the targeted-biopsy maximum grade group, else 0 | Discordance indicates spatial grade heterogeneity between sampling methods, which may be a marker of sampling variability and upgrading risk. | Ahdoot et al., NEJM 2020 (PMID: 32130814); Yerram et al., J Urol 2021 (PMID: 33356479) |
| grade_discordance_mag | Absolute difference between the systematic- and targeted-biopsy maximum Gleason grade groups | Greater magnitudes of grade discordance between sampling methods reflect greater disagreement between systematic and targeted sampling, indicating risk that true disease grade may be higher. | Ahdoot et al., NEJM 2020 (PMID: 32130814); Yerram et al., J Urol 2021 (PMID: 33356479) |

### Charlson Comorbidity Index (S6)

| Feature | Formula / Description | Clinical Rationale | Related Citation(s) |
|---|---|---|---|
| cci_composite | Weighted sum of 17 CCI components + age points | Standard Charlson weighted comorbidity score. Predicts competing mortality risk, informing AS eligibility | Kastner et al., Prostate Cancer Prostatic Dis 2006 (PMID: 16770340); Lin et al., Open Med 2019 (PMID: 31428684); Charlson et al., J. Clin. Epidemiol. 1994 (PMID: 7722560) |

**Interaction Features (S7).** Citations refer to each individual component of the engineered interactions, which were introduced to reduce task complexity for the XGBoost model.

| Feature | Formula / Description | Clinical Rationale | Related Citation(s) |
| --- | --- | --- | --- |
| psa_x_volume | PSA multiplied by prostate_volume | Captures non-linear PSA-volume relationship. PSA rises with both BPH and cancer; volume modifies interpretation. | Roobol et al., Eur Urol 2012 (PMID: 22104592) |
| psad_x_lesion_count | PSA_density multiplied by lesion_count | Higher PSAD combined with multiple lesions may magnify the probability of clinically significant cancer. | Pellegrino et al., Eur Urol Focus 2023 (PMID: 36270887) |
| pirads_x_pos_cores | PI-RADS * positive_cores | MRI suspicion level interacted with biopsy tumor burden. Multiplicatively may increase reclassification risk. | Wang et al., J Urol 2020 (PMID: 32716685) |
| pirads_x_cancer_size | PI-RADS multiplied by max_cancer_size | MRI suspicion interacted with pathological tumor size. Both independently predict upgrading. | Wang et al., J Urol 2020 (PMID: 32716685) |
| psa_x_pos_cores | PSA multiplied by positive_cores | PSA level interacted with core positivity. High PSA with many positive cores indicates extensive disease. | Cooperberg et al., JAMA Oncol 2020 (PMID: 32852532) |
| volume_x_lesion_size | prostate_volume multiplied by index_lesion_size | Gland volume interaction with lesion size. Captures combined variation and potential joint association with clinically significant disease. | Salami et al., J Magn Reson Imaging 2017 (PMID: 27405584) |
| psad_x_cancer_pct | PSA_density multiplied by max_cancer_percent | PSA density interacted with percent cancer per core. Both are independent predictors of clinically significant disease. | Umbehr et al., BJU Int 2014 (PMID: 23746233) |

**Laboratory Test Results (S8).** Laboratory test results were represented as the mean and last values recorded within the time window used for the study.

| Feature | Formula / Description | Clinical Rationale |
| --- | --- | --- |
| Creatinine | Serum creatinine (renal function) | Renal function governs candidacy for surgery, anesthesia, and contrast imaging; impaired function favors surveillance. |
| Urea Nitrogen | Blood urea nitrogen | Renal/volume status; a marker of systemic and renal fitness for definitive therapy. |
| Glucose | Serum glucose | Reflects diabetic/metabolic status, a comorbidity influencing operative risk and life-expectancy. |
| Sodium | Serum sodium | Electrolyte/volume homeostasis; abnormalities flag systemic illness affecting treatment tolerance. |
| Chloride | Serum chloride | Electrolyte/acid-base status; component of overall metabolic fitness. |
| Total CO2 | Serum bicarbonate (Total CO2) | Acid-base status; abnormalities indicate renal/metabolic compromise relevant to fitness. |
| Potassium | Serum potassium | Electrolyte status; cardiac/renal safety marker for peri-treatment risk. |

**Vital-Sign Features (S9).** Vital signs were represented as the mean and last values recorded within the time window used for the study.

| Feature (coverage) | Formula / Description | Clinical Rationale |
| --- | --- | --- |
| NURS Blood Pressure Systolic | Systolic blood pressure | Cardiovascular status/hypertension; peri-operative and anesthesia risk, influencing treatment candidacy. |
| NURS Blood Pressure Diastolic | Diastolic blood pressure | Cardiovascular status; component of operative-risk assessment. |
| NURS Heart Rate/Pulse | Heart rate / pulse | Cardiac status and acute-illness marker relevant to fitness for therapy. |
| NURS Respiratory Oxygen Saturation (SPO2) | Oxygen saturation (SpO2) | Pulmonary reserve; low SpO2 raises anesthesia risk and biases toward less-invasive management. |
| NURS Temperature | Body temperature | Acute illness/infection marker affecting treatment timing and fitness. |
| NURS Respiratory Rate | Respiratory rate | Cardiopulmonary status and acute-illness marker. |
